# Household Water Insecurity, Adult Undernutrition, and HIV Vulnerability in Rwanda: A Nationally Representative Cross-Sectional Analysis of the 2019–2020 and 2025 Demographic and Health Surveys

**DOI:** 10.64898/2026.12.21.26371178

**Authors:** Veronique Whittaker

**Author notes:** **Corresponding author:** Veronique Whittaker Mission Hall – Global Health and Clinical Sciences Building 550 – 16th Street, 3rd Floor San Francisco, CA 94158. **Author Contributions:** Conceptualization: VW. Data curation: VW. Formal analysis: VW. Methodology: VW. Visualization: VW. Writing – original draft: VW. Writing – review & editing: VW. **Funding Statement:** The authors received no specific funding for this work. **Competing Interests Statement:** The authors have declared that no competing interests exist. **Ethics Statement:** The 2019–2020 and 2025 Rwanda Demographic and Health Surveys (RDHS) protocols were reviewed and approved by the Rwanda National Ethics Committee (RNEC) and the ICF Institutional Review Board. Written informed consent was obtained from all adult participants before interviews and biomarker collection. For participants aged 15–17 years, written parental or guardian consent and adolescent assent were obtained in accordance with the approved survey protocols. The datasets were obtained through The DHS Program following registration and project authorization. Access to the de-identified datasets for this study was granted on 15 November 2026. The datasets were anonymized and de-identified before being made available to the investigators. According to University of California, San Francisco (UCSF) Human Research Protection Program guidelines, this secondary analysis of publicly available, de-identified data did not constitute human subjects research and was exempt from institutional review board review. No additional ethical approval or informed consent was required for the secondary analysis. **Declaration of Generative AI and AI-Assisted Technologies:** During the preparation of this manuscript, the author used Google Gemini (https://gemini.google.com) to assist with language editing, copyediting, streamlining prose, and troubleshooting R statistical analysis code. After using this tool, the author independently executed and verified all code, audited all cited references against primary sources, edited the content as needed, and takes full responsibility for the integrity and accuracy of the publication.

## Abstract

**Background:** Climate variability and water scarcity threaten nutrition and infectious disease control in East Africa. Evidence linking household water insecurity with nutritional and HIV outcomes remains limited in Rwanda.

**Methods:** We analyzed pooled, nationally representative cross-sectional data from women aged 15–49 years in the 2019–2020 (n = 14,629) and 2025 (n = 14,276) Rwanda Demographic and Health Surveys (N = 28,905). Household water insecurity was defined as reliance on an unimproved drinking water source or round-trip collection time ≥30 minutes. Survey-weighted logistic regression estimated adjusted odds ratios (aORs) for underweight (n = 13,643), anemia (n = 7,296; 2019–2020 only), laboratory-confirmed HIV seropositivity (n = 14,415), and never having been tested for HIV (n = 28,890). Models adjusted for sociodemographic, household asset, geographic, and survey-wave characteristics. Urban–rural stratification and sensitivity analyses were conducted.

**Results:** Overall, 53.0% (95% CI: 51.4%–54.6%) of women experienced water insecurity, declining from 54.4% in 2019–2020 to 51.7% in 2025. Prevalence was higher in rural than urban areas (63.5% vs. 22.8%) and in Eastern Province than Kigali (63.9% vs. 21.6%). Associations with underweight (aOR = 1.12, 95% CI: 0.94–1.34) and never having been tested for HIV (aOR = 1.03, 95% CI: 0.94–1.13) were nonsignificant after adjustment. Urban–rural residence modified the association with never having been tested (p for interaction = 0.010). Water insecurity was inversely associated with HIV seropositivity (aOR = 0.78, 95% CI: 0.62–0.98), with a stronger inverse association among severely water-insecure women (aOR = 0.60, 95% CI: 0.42–0.87).

**Conclusions:** Household water insecurity remains widespread and geographically unequal in Rwanda. Its inverse association with HIV seropositivity should not be interpreted causally. Climate-resilient water infrastructure and integrated nutrition and HIV services are important priorities for equitable public health.

## Introduction

Climate variability, erratic rainfall, and intensifying hydrological stress increasingly threaten public health across sub-Saharan Africa, particularly in agrarian economies reliant on rain-fed agriculture and decentralized surface or spring water systems [1,2]. Household water insecurity, encompassing both inadequate water quality and burdensome collection times, operates as a foundational social and environmental determinant of health [3,4]. Beyond direct diarrheal transmission, insufficient household water compromises hygiene, food preparation, and agricultural subsistence, while long daily collection journeys expend substantial caloric energy and constrain time available for healthcare utilization [5,6].

In East Africa, emerging syndemic frameworks underscore how climate-sensitive resource insecurities intersect with undernutrition and HIV vulnerability [7,8]. Food and water scarcity can accelerate adult weight loss and micronutrient deficiencies, impair antiretroviral therapy (ART) adherence, and disrupt routine engagement with HIV prevention and testing services [9,10]. Conversely, infectious disease epidemiology across sub-Saharan Africa frequently exhibits complex spatial patterning: while water scarcity concentrates in remote rural communities, HIV prevalence often clusters along urban centers, transport corridors, and commercial hubs where water infrastructure is comparatively developed [11,12]. Disentangling structural confounding from direct biological and behavioral pathways requires nationally representative data capable of evaluating both nutritional and HIV outcomes across urban and rural strata.

Rwanda provides a compelling setting to examine these intersections. Over the past two decades, Rwanda has achieved major gains in universal health coverage (*Mutuelle de Santé*), community health worker deployment, decentralized HIV testing and treatment, and rural water infrastructure expansion [13,14]. Nevertheless, steep topography, seasonal dry spells, particularly in the Eastern and Southern provinces, and rapid demographic growth continue to challenge equitable water access [15]. With the release of the 2025 Rwanda Demographic and Health Survey (RDHS) alongside the 2019–2020 RDHS, it is now possible to evaluate contemporary national trends in household water insecurity and test its associations with both nutritional status and biomarker-confirmed HIV outcomes.

Using pooled, nationally representative data from the 2019–2020 and 2025 Rwanda Demographic and Health Surveys (RDHS; N = 28,905), this study addressed three primary research questions:

1. *What is the national, provincial, and urban–rural prevalence of household water insecurity among women of reproductive age in Rwanda across the 2019–2020 and 2025 survey rounds?*
2. *Is household water insecurity independently associated with adult underweight (BMI < 18*.*5 kg/m*^*2*^*), any anemia, laboratory-confirmed HIV seropositivity, and never having been tested for HIV among Rwandan women?*
3. *Do associations between household water insecurity, undernutrition, and HIV vulnerability differ between rural and urban settings or follow a dose–response severity gradient?*

## Materials and methods

### Study design and data sources

We conducted a secondary cross-sectional analysis of two independent, nationally representative surveys: the 2019–2020 Rwanda Demographic and Health Survey (RDHS; fieldwork November 2019–June 2020) and the 2025 RDHS (fieldwork June–October 2025), implemented by the National Institute of Statistics of Rwanda (NISR) with technical assistance from ICF through The DHS Program [16,17]. Both surveys utilized a stratified, two-stage cluster sampling design anchored to Rwanda’s national census sampling frames, in which enumeration areas (clusters) stratified by district and urban–rural residence were selected with probability proportional to size, followed by systematic household sampling. All women aged 15–49 years who were usual household members or slept in sampled households the night before the survey were eligible for individual interviews. In a random 50% subsample of sampled households, eligible women underwent anthropometric measurements, hemoglobin testing, and anonymous linked HIV serology.

For each survey wave, we merged the Household Recode (RWHR81FL and RWHR91FL), Individual Women’s Recode (RWIR81FL and RWIR91FL), and HIV Test Results Recode (RWAR81FL and RWAR91FL) at the respondent level. This study is reported in accordance with the Strengthening the Reporting of Observational Studies in Epidemiology (STROBE) guidelines for cross-sectional studies (S1 Checklist) [18].

### Ethics statement

The 2019–2020 and 2025 Rwanda Demographic and Health Surveys (RDHS) protocols were reviewed and approved by the Rwanda National Ethics Committee (RNEC) and the ICF Institutional Review Board. Written informed consent was obtained from all adult participants before interviews and biomarker collection. For participants aged 15–17 years, written parental or guardian consent and adolescent assent were obtained in accordance with the approved survey protocols. The datasets were obtained through The DHS Program following registration and project authorization. Access to the de-identified datasets for this study was granted on 15 November 2026. The datasets were anonymized and de-identified before being made available to the investigators. According to University of California, San Francisco (UCSF) Human Research Protection Program guidelines, this secondary analysis of publicly available, de-identified data did not constitute human subjects research and was exempt from institutional review board review. No additional ethical approval or informed consent was required for the secondary analysis.

### Study population

Across both survey waves, 28,917 women aged 15–49 years completed individual interviews (n = 14,634 in 2019–2020 and n = 14,283 in 2025). After excluding 12 respondents with missing or unknown drinking water collection times (hv204 = 998 or 999), the primary analytic sample comprised 28,905 women (n = 14,629 in 2019–2020 and n = 14,276 in 2025).

Outcome-specific analytic samples reflected DHS biomarker eligibility and data completeness:

- **Adult underweight:** n = 13,643 non-pregnant women with valid measured height and weight. Currently pregnant women (v213 = 1) and respondents outside the anthropometric subsample or with missing measurements were excluded.
- **Any anemia:** n = 7,296 women in the 2019–2020 hemoglobin biomarker subsample. Although hemoglobin testing was conducted in the 2025 RDHS, v457 values were unpopulated in the public-use individual recode file at the time of analysis.
- **HIV seropositivity:** n = 14,415 women with definitive laboratory-confirmed HIV test results across both waves, excluding two indeterminate specimens in 2019–2020 and two inconclusive specimens in 2025.
- **Never tested for HIV:** n = 28,890 women with valid self-reported lifetime HIV testing data, excluding 15 missing responses in 2025.

### Measures

#### Primary exposure: Household water insecurity

Informed by World Health Organization (WHO) and United Nations Children’s Fund (UNICEF) Joint Monitoring Programme (JMP) indicators [19], we constructed an operational composite measure of household water insecurity (1 = water-insecure; 0 = water-secure) combining drinking water source quality (hv201) and round-trip collection time (hv204).

- **Unimproved drinking water source:** Coded as 1 for unprotected wells (32), unprotected springs (42), surface water (river, dam, lake, pond, stream, canal, or irrigation channel; 43), tanker trucks (61), carts with small tanks (62), or other unimproved sources (96). Sources coded as 0 included piped water (11– 14), tube wells or boreholes (21), protected wells (31), protected springs (41), rainwater (51), and bottled water (71).
- **Extended collection time (≥30 minutes):** Water on premises (hv204 = 996) was coded as 0 minutes. Round-trip collection times of ≥30 minutes were coded as 1, and collection times of <30 minutes were coded as 0.

Households were classified as water-insecure if they experienced either an unimproved drinking water source or a round-trip collection time of ≥30 minutes.

Because delivered water from tanker trucks and small carts (hv201 codes 61–62) represents an intermediate category across water-ladder definitions, we evaluated alternative source classifications reclassifying tanker trucks and carts as improved sources in sensitivity analyses.

To evaluate dose–response associations, we also defined a three-level water insecurity severity gradient:

- **0 = Water-secure:** Improved drinking water source and collection time <30 minutes.
- **1 = Moderately water-insecure:** Either an unimproved drinking water source or collection time ≥30 minutes.
- **2 = Severely water-insecure:** Both an unimproved drinking water source and collection time ≥30 minutes.

#### Outcomes

Four nutritional and HIV vulnerability outcomes were evaluated:

- **Adult underweight:** Body mass index (BMI), calculated as weight in kilograms divided by height in meters squared, <18.5 kg/m^2^ among non-pregnant women. BMI was derived from standardized anthropometric measurements (v445 / 100).
- **Any anemia:** Categorical DHS anemia status (v457; codes 1–3 = mild, moderate, or severe anemia versus code 4 = non-anemic), derived by DHS from altitude-adjusted blood hemoglobin concentration (v456; <12.0 g/dL among non-pregnant women or <11.0 g/dL among pregnant women) in the 2019–2020 RDHS.
- **HIV seropositivity:** Definitive positive versus negative laboratory-confirmed HIV test result (hiv03) from linked dried blood spot specimens.
- **Never tested for HIV:** Self-reported absence of ever having been tested for HIV before the interview (v781 = 0 versus v781 = 1).

#### Covariates

Multivariable models adjusted for individual sociodemographic characteristics, including age group (15–24, 25–34, or 35–49 years), educational attainment (no education, primary, or secondary or higher), and marital status (never married, married or living together, or widowed, divorced, or separated).

Models also adjusted for non-water household asset indicators, specifically household electricity access (hv206) and improved flooring material (hv213), to prevent over-adjustment and mathematical collinearity with the composite DHS wealth index, which incorporates drinking water source in its construction. Additional covariates included urban versus rural residence (v025), administrative province (Kigali, South, West, North, or East; v024), and survey wave (2019–2020 versus 2025). Survey wave was omitted from the 2019–2020 anemia model.

In sensitivity analyses, we replaced the individual household asset indicators with the full five-category DHS household wealth quintile (v190: poorest, poorer, middle, richer, or richest).

#### Statistical analysis

All analyses accounted for the complex multistage cluster sampling design, stratification, and unequal selection probabilities using the survey package in R (version 4.6.2). To appropriately pool the 2019–2020 and 2025 survey rounds, primary sampling units (v021) and sampling strata (v023) were nested within survey wave using interaction (survey_year, v021) and interaction (survey_year, v023), respectively. Normalized individual sampling weights (v005 / 1,000,000) were applied for nutritional and HIV testing models, and specialized HIV biomarker sampling weights (hiv05 / 1,000,000) were applied for HIV seropositivity models.

First, we computed survey-weighted prevalence estimates and 95% confidence intervals (CIs) for household water insecurity and each health outcome overall, by survey wave, and across sociodemographic and provincial subgroups (Table 1).

**Table 1.** Weighted Prevalence of Household Water Insecurity and Health Outcomes Among Women Aged 15–49 Years in Rwanda (2019–2020 and 2025 RDHS, N = 28,905).

| **Characteristic / Indicator** | **Unweighted n** | **Weighted Prevalence (%)** | **95% Confidence Interval** |
|---|---|---|---|
| **Primary Exposure & Components** |  |  |  |
| **Household water insecurity (composite)** | **28,905** | **53.0%** | **51.4%–54.6%** |
| Unimproved drinking water source | 28,905 | 18.3% | 16.9%–19.6% |
| Round-trip collection time ≥ 30 minutes | 28,905 | 48.5% | 47.0%–50.0% |
| **Water Insecurity by Survey Wave** |  |  |  |
| 2019–2020 RDHS | 14,629 | 54.4% | 52.0%–56.8% |
| 2025 RDHS | 14,276 | 51.7% | 49.5%–53.8% |
| **Water Insecurity by Residence & Province** |  |  |  |
| Urban residence | 8,837 | 22.8% | 20.1%–25.6% |
| Rural residence | 20,068 | 63.5% | 61.6%–65.5% |
| Kigali | 3,670 | 21.6% | 18.0%–25.2% |
| Southern Province | 6,905 | 59.5% | 56.6%–62.5% |
| Western Province | 6,539 | 55.0% | 51.7%–58.3% |
| Northern Province | 4,522 | 53.6% | 49.2%–57.9% |
| Eastern Province | 7,269 | 63.9% | 60.1%–67.6% |
| **Water Insecurity by Education & Wealth** |  |  |  |
| No education | 2,287 | 65.7% | 63.0%–68.3% |
| Primary education | 16,291 | 59.9% | 58.2%–61.5% |
| Secondary or higher education | 10,327 | 39.0% | 37.1%–40.9% |
| Poorest wealth quintile | 5,485 | 75.1% | 73.1%–77.1% |
| Poorer wealth quintile | 5,382 | 69.4% | 67.2%–71.6% |
| Middle wealth quintile | 5,397 | 64.7% | 62.4%–66.9% |
| Richer wealth quintile | 5,735 | 48.4% | 45.9%–50.9% |
| Richest wealth quintile | 6,906 | 16.2% | 14.3%–18.1% |
| **Health Outcomes (Overall Weighted Prevalence)** |  |  |  |
| Adult underweight (BMI < 18.5 kg/m<sup>2</sup>) | 13,643 | 5.3% | 4.9%–5.7% |
| Any anemia (2019–2020 subsample) | 7,296 | 13.1% | 12.1%–14.1% |
| HIV seropositivity (biomarker subsample) | 14,415 | 3.2% | 2.9%–3.5% |
| Never tested for HIV | 28,890 | 21.0% | 20.4%–21.6% |

*Note: Percentages and 95% confidence intervals account for complex multistage cluster sampling, wave-nested strata, and normalized DHS sampling weights. Household water insecurity was defined as relying on an unimproved drinking water source or spending ≥ 30 minutes round-trip collecting water.*

Next, we fitted design-based generalized linear models (svyglm with a quasibinomial family and logit link) to estimate unadjusted crude odds ratios (cORs) and multivariable adjusted odds ratios (aORs), with corresponding 95% CIs (Table 2).

**Table 2.** Survey-Weighted Logistic Regression Models Examining Associations Between Household Water Insecurity and Health Outcomes in Rwanda (2019–2020 and 2025 RDHS).

| **Health Outcome** | **Water-Secure Prevalence (%)** | **Water-Insecure Prevalence (%)** | **Unadjusted cOR (95% CI)** | **p-value** | **Adjusted aOR (95% CI)** | **p-value** |
|---|---|---|---|---|---|---|
| Adult underweight (n = 13,643) | 4.6% | 6.0% | 1.32 (1.12–1.56) | 0.0008 | 1.12 (0.94–1.34) | 0.214 |
| Any anemia (n = 7,296)<sup>a</sup> | 13.4% | 12.9% | 0.96 (0.81–1.13) | 0.604 | 0.90 (0.76–1.07) | 0.218 |
| **HIV seropositivity (n = 14,415)** | **3.6%** | **2.8%** | **0.77 (0.63–0.94)** | **0.010** | **0.78 (0.62–0.98)** | **0.030** |
| Never tested for HIV (n = 28,890) | 20.4% | 21.5% | 1.07 (1.01–1.14) | 0.027 | 1.03 (0.94–1.13) | 0.516 |

*Note: cOR = crude odds ratio; aOR = adjusted odds ratio; CI = confidence interval. Multivariable models adjusted for age group, educational attainment, marital status, household electricity, improved flooring, urban/rural residence, province, and survey wave.*
*<sup>a</sup>Collected in the 2019–2020 RDHS subsample only.*

To evaluate geographic effect modification and exposure severity, we stratified multivariable models by urban versus rural residence, tested multiplicative interaction terms (water_insecure × rural), and estimated dose–response associations across the three-level water insecurity severity gradient (Table 3).

**Table 3.** Urban–Rural Stratified Associations, Effect Modification, Dose–Response Severity Gradient, and Sensitivity Analyses (Adjusted Odds Ratios, 95% CI).

| **Model / Subgroup** | **Adult Underweight aOR (95% CI)** | **Any Anemia aOR (95% CI)** | **HIV Seropositivity aOR (95% CI)** | **Never Tested for HIV aOR (95% CI)** |
|---|---|---|---|---|
| **Urban–Rural Stratification** |  |  |  |  |
| Urban women | 1.46 (0.96–2.21), p = 0.078 | 0.66 (0.41–1.09), p = 0.103 | 0.80 (0.51–1.27), p = 0.348 | 0.84 (0.67–1.04), p = 0.111 |
| Rural women | 1.07 (0.88–1.30), p = 0.492 | 0.95 (0.79–1.15), p = 0.598 | 0.75 (0.58–0.97), p = 0.025 | 1.09 (0.98–1.20), p = 0.106 |
| **Interaction p-value (Water × Rural)** | **p = 0.365** | **p = 0.067** | **p = 0.235** | **p = 0.010** |
| **Dose–Response Severity Gradient (Ref: Water-secure)** |  |  |  |  |
| Moderate (unimproved OR ≥ 30 min) | 1.11 (0.91–1.34), p = 0.301 | 0.93 (0.77–1.11), p = 0.394 | 0.83 (0.65–1.06), p = 0.128 | 1.04 (0.94–1.14), p = 0.457 |
| **Severe (unimproved AND ≥ 30 min)** | **1.17 (0.92–1.48), p = 0.195** | **0.82 (0.63–1.05), p = 0.110** | **0.60 (0.42–0.87), p = 0.0077** | **1.01 (0.89–1.15), p = 0.872** |
| **Sensitivity Analyses** |  |  |  |  |
| Adjusted for DHS wealth quintile (v190) | 1.05 (0.88–1.26), p = 0.602 | 0.90 (0.76–1.07), p = 0.237 | 0.74 (0.59–0.93), p = 0.0098 | 1.05 (0.95–1.15), p = 0.351 |
| Tanker/cart coded improved (hv201: 61–62) | 1.11 (0.93–1.34), p = 0.238 | 0.90 (0.76–1.07), p = 0.232 | 0.78 (0.62–0.98), p = 0.031 | 1.03 (0.94–1.13), p = 0.529 |
| Stricter collection time (> 60 min) | 1.05 (0.87–1.27), p = 0.600 | 0.83 (0.69–1.00), p = 0.053 | 0.75 (0.58–0.97), p = 0.031 | 1.03 (0.93–1.13), p = 0.601 |
| Equal 50%/50% survey-wave weighting | 1.12 (0.94–1.35), p = 0.208 | 0.90 (0.76–1.07), p = 0.218 | 0.78 (0.62–0.98), p = 0.032 | 1.03 (0.94–1.13), p = 0.534 |

*Note: All models adjusted for age group, educational attainment, marital status, household electricity, improved flooring (except wealth-quintile sensitivity model), province, and survey wave (except 2019–2020 anemia models).* ***Bolded values indicate statistically significant associations (p < 0.05).***

Finally, we conducted extensive sensitivity analyses evaluating:

1. Adjustment for the full DHS household wealth quintile (v190).
2. Alternative exposure specifications, including reclassifying tanker trucks and small carts (hv201 codes 61–62) as improved sources as an alternative source classification, separating source-only and collection-time-only exposures, and applying a stricter collection-time threshold of >60 minutes.
3. Equal 50%/50% survey-wave weighting across the 2019–2020 and 2025 rounds, implemented by rescaling normalized sampling weights within each survey wave (wt / sum(wt) × 0.5) so that each wave contributed exactly half of the total survey weight rather than altering unweighted sample sizes.
4. Wave-stratified models examining the 2019–2020 and 2025 rounds separately.
5. Generalized variance inflation factor (GVIF) diagnostics to assess multicollinearity, with all adjusted GVIF values GVIF^(1/(2 × Df)) <1.30 across covariates.

Two-sided p-values <0.05 were considered statistically significant.

## Results

### Prevalence and distribution of household water insecurity

Across the pooled 2019–2025 sample (N = 28,905), 53.0% (95% CI: 51.4%–54.6%) of Rwandan women lived in water-insecure households. Water insecurity was driven primarily by round-trip water collection times of ≥30 minutes (48.5%, 95% CI: 47.0%–50.0%), alongside unimproved drinking water sources (18.3%, 95% CI: 16.9%–19.6%) (Table 1, S1 Table). National water insecurity declined modestly from 54.4% (95% CI: 52.0%– 56.8%) in 2019–2020 to 51.7% (95% CI: 49.5%–53.8%) in 2025.

Substantial geographic and socioeconomic disparities persisted across survey waves **(Table 1, Fig 1)**. Rural women were nearly three times as likely to experience household water insecurity as urban women (63.5% [95% CI: 61.6%–65.5%] versus 22.8% [95% CI: 20.1%–25.6%]).

**Fig 1.**
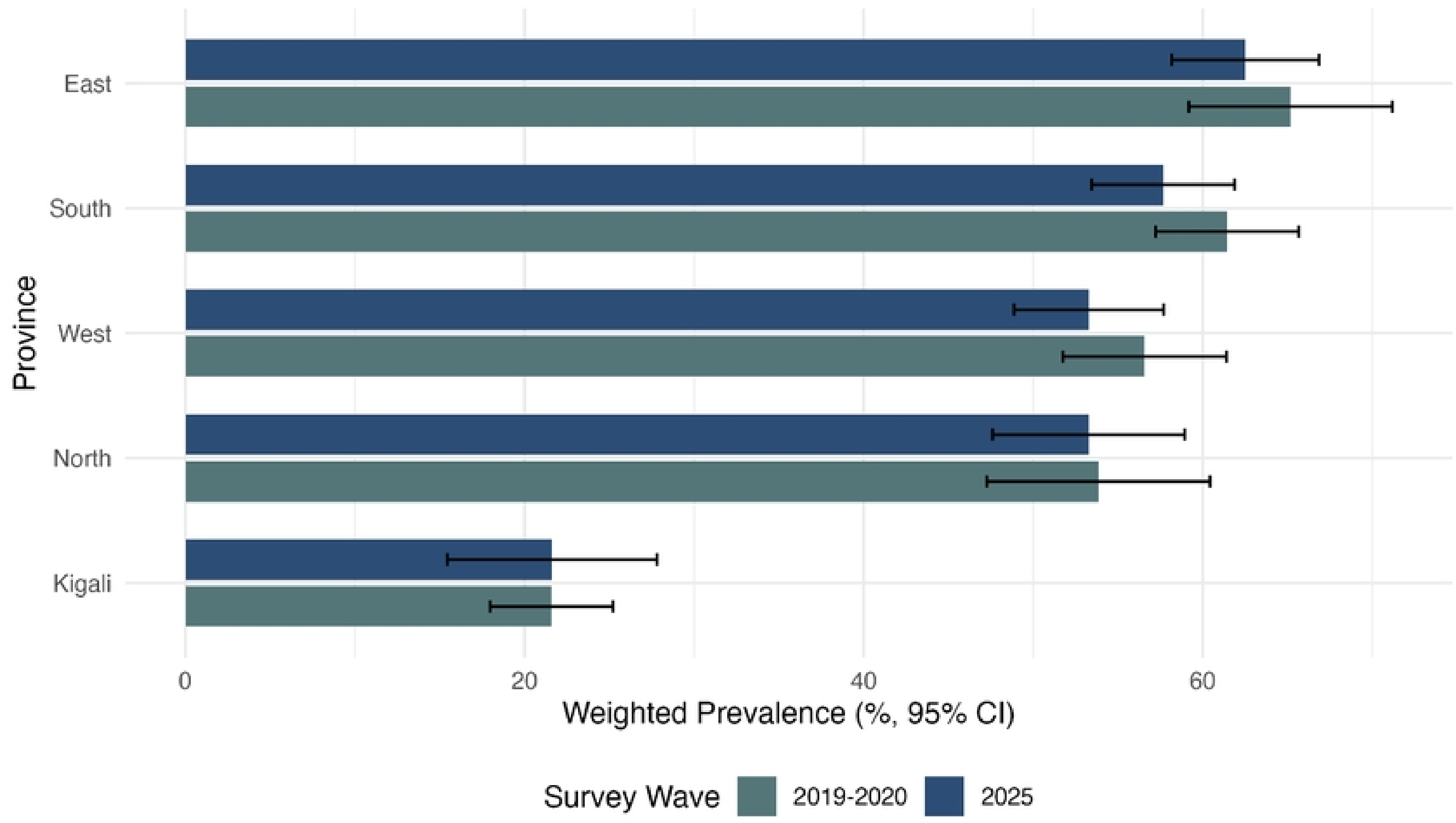
Weighted prevalence of household water insecurity across Rwanda’s five provinces, 2019–2020 and 2025. Bars represent survey-weighted prevalence estimates (%) and horizontal error bars indicate 95% confidence intervals among women aged 15–49 years (N = 28,905) participating in the 2019–2020 (n = 14,629) and 2025 (n = 14,276) Rwanda Demographic and Health Surveys (RDHS). Household water insecurity was defined as reliance on an unimproved drinking water source or spending ≥30 minutes on a round trip to collect water. Provincially, water insecurity was highest in Eastern Province (63.9%, 95% CI: 60.1%–67.6%) and Southern Province (59.5%, 95% CI: 56.6%–62.5%), followed by Western Province (55.0%, 95% CI: 51.7%–58.3%) and Northern Province (53.6%, 95% CI: 49.2%–57.9%), compared with 21.6% (95% CI: 18.0%–25.2%) in Kigali. Water insecurity also followed a steep socioeconomic gradient, affecting 75.1% (95% CI: 73.1%–77.1%) of women in the poorest wealth quintile versus 16.2% (95% CI: 14.3%–18.1%) in the richest quintile.

### Associations between household water insecurity and health outcomes

Overall weighted outcome prevalence was 5.3% (95% CI: 4.9%–5.7%) for adult underweight, 13.1% (95% CI: 12.1%–14.1%) for any anemia (2019–2020), 3.2% (95% CI: 2.9%–3.5%) for laboratory-confirmed HIV seropositivity, and 21.0% (95% CI: 20.4%–21.6%) for never having been tested for HIV.

In unadjusted analyses (Table 2), women experiencing household water insecurity had 32% higher odds of adult underweight (cOR = 1.32, 95% CI: 1.12–1.56, p = 0.0008) and 7% higher odds of never having been tested for HIV (cOR = 1.07, 95% CI: 1.01–1.14, p = 0.027) compared with water-secure women.

However, after adjusting for age, education, marital status, household electricity, improved flooring, urban–rural residence, province, and survey wave, both associations attenuated and were no longer statistically significant (underweight: aOR = 1.12, 95% CI: 0.94–1.34, p = 0.214; never tested for HIV: aOR = 1.03, 95% CI: 0.94– 1.13, p = 0.516) **(Fig 2)**.

**Fig 2.**
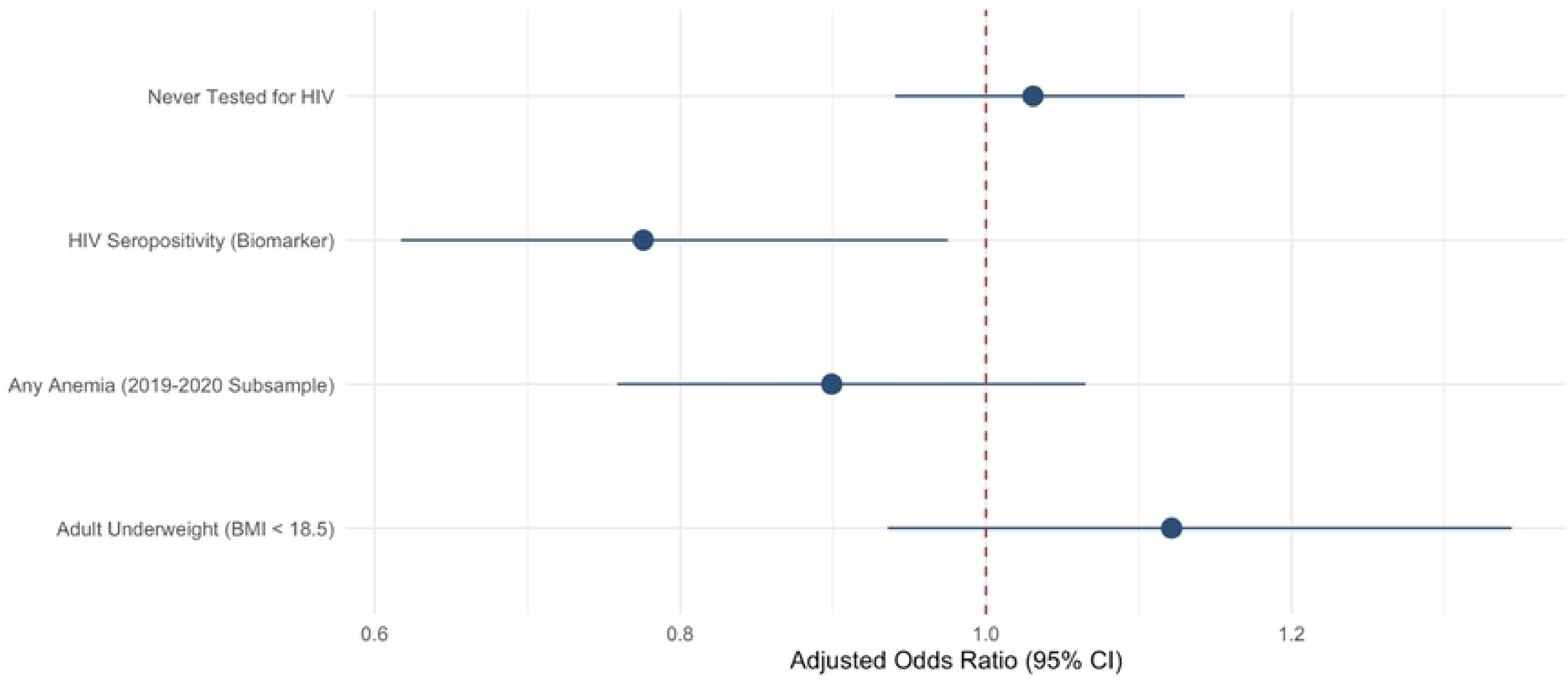
Multivariable-adjusted associations between household water insecurity and nutritional and HIV outcomes in Rwanda, 2019–2020 and 2025. Points represent survey-weighted adjusted odds ratios (aORs), and horizontal lines indicate 95% confidence intervals derived from multivariable survey-weighted logistic regression models. Models were adjusted for age group, educational attainment, marital status, household electricity, improved flooring, urban–rural residence, province, and survey wave. Survey wave was omitted from the 2019–2020 anemia subsample. The vertical dashed red line indicates the null value (aOR = 1.0). Any anemia was not significantly associated with water insecurity in either unadjusted (cOR = 0.96, 95% CI: 0.81–1.13, p = 0.604) or adjusted models (aOR = 0.90, 95% CI: 0.76–1.07, p = 0.218). Conversely, household water insecurity was inversely associated with laboratory-confirmed HIV seropositivity in both unadjusted (cOR = 0.77, 95% CI: 0.63–0.94, p = 0.010) and fully adjusted models (aOR = 0.78, 95% CI: 0.62–0.98, p = 0.030). This corresponded to 22% lower adjusted odds of HIV seropositivity among water-insecure women (weighted HIV prevalence: 2.8% versus 3.6%) **(Table 2, Fig 2)**.

### Urban–rural stratification, dose–response gradient, and sensitivity analyses

In stratified models (Table 3), urban–rural residence significantly modified the association between household water insecurity and never having been tested for HIV (p for interaction = 0.010), with point estimates trending in opposite directions across rural (aOR = 1.09, 95% CI: 0.98–1.20, p = 0.106) and urban settings (aOR = 0.84, 95% CI: 0.67–1.04, p = 0.111).

For adult underweight, the adjusted point estimate was elevated in urban areas (aOR = 1.46, 95% CI: 0.96– 2.21, p = 0.078) compared with rural areas (aOR = 1.07, 95% CI: 0.88–1.30, p = 0.492), although the interaction term did not reach statistical significance (p for interaction = 0.365).

The inverse association with HIV seropositivity was statistically significant among rural women (aOR = 0.75, 95% CI: 0.58–0.97, p = 0.025) and similar in magnitude among urban women (aOR = 0.80, 95% CI: 0.51–1.27, p = 0.348; p for interaction = 0.235).

In dose–response analyses examining the three-level water insecurity severity gradient (Table 3), HIV seropositivity exhibited a stepwise inverse gradient. Compared with water-secure women, adjusted odds were 17% lower among moderately water-insecure women (aOR = 0.83, 95% CI: 0.65–1.06, p = 0.128) and 40% lower among severely water-insecure women experiencing both an unimproved source and a collection time of ≥30 minutes (aOR = 0.60, 95% CI: 0.42–0.87, p = 0.0077).

Underweight odds increased modestly across moderate (aOR = 1.11, 95% CI: 0.91–1.34) and severe categories (aOR = 1.17, 95% CI: 0.92–1.48), without reaching statistical significance.

In sensitivity analyses substituting the five-category DHS wealth quintile for individual household assets, findings remained virtually unchanged (HIV seropositivity: aOR = 0.74, 95% CI: 0.59–0.93, p = 0.0098; underweight: aOR = 1.05, 95% CI: 0.88–1.26, p = 0.602).

Results remained robust across extensive sensitivity analyses. These included reclassifying tanker trucks and small carts as improved water sources (hv201 codes 61–62), for which the association with HIV seropositivity remained statistically significant (aOR = 0.78, 95% CI: 0.62–0.98, p = 0.031); applying a stricter water collection time threshold of more than 60 minutes (aOR = 0.75, 95% CI: 0.58–0.97, p = 0.031); and applying equal weighting to the 2019–2020 and 2025 survey rounds (50% each), which yielded a similar association (aOR = 0.78, 95% CI: 0.62–0.98, p = 0.032). In wave-stratified models examining each survey round separately, the inverse association with HIV seropositivity was concentrated in the 2019–2020 RDHS (aOR = 0.67, 95% CI: 0.50–0.89, p = 0.0067) and attenuated in the 2025 RDHS (aOR = 0.94, 95% CI: 0.65–1.35, p = 0.725), whereas adult underweight was null in 2019–2020 (aOR = 1.01, 95% CI: 0.79–1.28, p = 0.949) and trended higher in 2025 (aOR = 1.29, 95% CI: 0.99–1.70, p = 0.060).

## Discussion

Using pooled, nationally representative data from 28,905 women across the 2019–2020 and 2025 Rwanda Demographic and Health Surveys, this study provides an updated assessment of household water insecurity and its intersections with nutrition and HIV in Rwanda. Three core findings carry direct implications for climate-resilient health policy and rural health equity.

First, despite notable national infrastructure investments, more than half (53.0%) of Rwandan women remained household water-insecure across 2019–2025, with a modest 2.7-percentage-point reduction between 2019–2020 (54.4%) and 2025 (51.7%). Crucially, nearly half of all women (48.5%) spent 30 minutes or more per round trip fetching water, reflecting Rwanda’s hilly terrain and reliance on off-premises public standpipes and protected springs. Rural women faced nearly triple the burden of urban residents (63.5% versus 22.8%).

Provincial disparities remained entrenched, with approximately two-thirds of women in Eastern Province (63.9%) and three-fifths in Southern Province (59.5%) experiencing water insecurity, compared with approximately one-fifth in Kigali (21.6%). These regions correspond closely to Rwanda’s semiarid eastern lowlands and drought-prone agricultural corridors, underscoring the vulnerability of household water access to seasonal rainfall variability [15].

Second, our comparison of unadjusted and multivariable-adjusted models demonstrates the importance of accounting for socioeconomic and geographic confounding when evaluating water–nutrition and water–care linkages. Although water-insecure women had significantly higher crude odds of adult underweight (cOR = 1.32) and never having been tested for HIV (cOR = 1.07), adjustment for household assets, education, and rural or provincial location attenuated both associations toward the null.

This attenuation suggests two complementary dynamics: (1) adult underweight is more closely associated with broader socioeconomic and geographic disadvantages than with household water insecurity considered independently; and (2) Rwanda’s decentralized community health worker network and widespread integration of HIV testing into routine primary and antenatal care may buffer aggregate testing uptake against household water barriers [13,14].

Notably, significant urban–rural effect modification for never having been tested for HIV (p for interaction = 0.010) suggests divergent patterns across settings, with higher adjusted odds among rural women (aOR = 1.09) and lower adjusted odds among urban women (aOR = 0.84), although neither stratum-specific association independently reached statistical significance. These findings support geographically differentiated HIV testing strategies, particularly community-based outreach in rural settings.

Third, the inverse association between household water insecurity and laboratory-confirmed HIV seropositivity (aOR = 0.78), with a stronger inverse association among severely water-insecure women (aOR = 0.60), highlights an important epidemiological divergence between the geographic distribution of HIV and climate-related vulnerabilities in Rwanda.

Consistent with broader patterns of HIV epidemiology in sub-Saharan Africa, HIV prevalence may be concentrated in urban centers, commercial corridors, and transport hubs where water infrastructure is comparatively developed, whereas remote rural communities often experience greater household water insecurity alongside different underlying HIV prevalence patterns [11,16].

However, this inverse association should not be interpreted as evidence that water insecurity protects against HIV infection. Rather, it may reflect underlying geographic, socioeconomic, and demographic differences in HIV prevalence that are not fully captured by measured covariates. Among all women, weighted HIV prevalence was 2.8% in water-insecure households compared with 3.6% in water-secure households.

Importantly, these overall estimates should not be interpreted as rural-specific HIV prevalence. Although the inverse association was statistically significant among rural women (aOR = 0.75), the urban–rural interaction was not statistically significant (p for interaction = 0.235), providing insufficient evidence that this association differs between rural and urban settings.

Nevertheless, lower observed HIV prevalence among water-insecure women does not diminish their potential vulnerability to overlapping environmental, nutritional, and healthcare-access disadvantages. Potential pathways, including the physical burden of water collection, barriers to healthcare engagement, and disruptions in antiretroviral therapy (ART) adherence during climate-related shocks, warrant further investigation [7,9,10].

Integrating water-access screening, household water treatment and storage support, and nutritional services into decentralized rural health and HIV programs may help address these overlapping vulnerabilities.

### Strengths and limitations

Strengths of this study include the large, nationally representative pooled sample spanning the 2019–2020 and newly released 2025 RDHS, an operational water insecurity measure informed by WHO/UNICEF Joint Monitoring Programme (JMP) indicators, laboratory-confirmed HIV serology, and rigorous complex survey weighting with wave-nested sampling clusters and strata.

Several limitations merit consideration.

First, the cross-sectional design precludes causal inference, and reverse causality or residual geographic and socioeconomic confounding cannot be excluded. In particular, HIV seropositivity represents prevalent infection rather than incident infection or HIV acquisition risk.

Second, although hemoglobin testing was conducted in the 2025 RDHS, all hemoglobin and anemia variables (v456, v456a, v457, and v457a) were unpopulated in the public-use individual recode file (RWIR91FL.dta) at the time of analysis, restricting the anemia analysis to the 2019–2020 wave and preventing assessment of temporal changes across the pooled period.

Third, DHS water indicators capture primary drinking water source and round-trip collection time but do not measure seasonal water intermittency, water contamination at the point of use, or the experiential dimensions of household water insecurity captured by scales such as the Household Water Insecurity Experiences (HWISE) scale [3].

Fourth, self-reported lifetime HIV testing (v781) reflects whether respondents had ever been tested rather than testing within the preceding 12 months and may be subject to recall and social desirability biases.

Finally, although models adjusted for several important sociodemographic and geographic characteristics, residual differences in HIV service availability, population composition, and unmeasured socioeconomic conditions may partially explain the observed inverse association between household water insecurity and HIV seropositivity.

Future longitudinal and climate-linked studies should integrate experiential water insecurity metrics, subnational precipitation anomalies, and measures of healthcare utilization and ART adherence to better characterize potential pathways linking climate-sensitive resource insecurity with nutritional and HIV-related health outcomes.

## Conclusion

Household water insecurity remains widespread in Rwanda, disproportionately affecting rural and socioeconomically disadvantaged women despite modest improvements between 2019–2020 and 2025. Although adjusted associations with underweight and never having been tested for HIV were attenuated after accounting for sociodemographic and geographic factors, household water insecurity was inversely associated with laboratory-confirmed HIV seropositivity, underscoring the complex and geographically patterned relationship between environmental and health vulnerabilities.

These findings highlight the importance of interpreting water insecurity within broader socioeconomic and epidemiological contexts rather than as an isolated determinant of health. Strengthening climate-resilient rural water infrastructure, expanding community-based healthcare access, and integrating water, nutrition, and HIV services may help address intersecting vulnerabilities among women. Longitudinal and climate-linked research is needed to clarify the pathways underlying these associations and inform equitable, context-specific public health interventions.

## Supporting Information

S1 File. Reproducible R statistical analysis script. S1 Checklist. STROBE Statement: checklist of items that should be included in reports of cross-sectional studies. S1 Table. Baseline sociodemographic, household, and geographic characteristics and outcome subsample denominators stratified by household water insecurity status.

## Declaration of Generative AI and AI-assisted Technologies in the Writing Process

During the preparation of this manuscript, the author used Google Gemini (https://gemini.google.com) to assist with language editing, copyediting, streamlining prose, and troubleshooting R statistical analysis code. After using this tool, the author independently executed and verified all code, audited all cited references against primary sources, edited the content as needed, and takes full responsibility for the integrity and accuracy of the publication.

## Author Contributions

Conceptualization: VW. Data curation: VW. Formal analysis: VW. Methodology: VW. Visualization: VW. Writing – original draft: VW. Writing – review & editing: VW.

## Data Availability Statement

The data supporting the findings of this study are available from The DHS Program upon free user registration and approval of a research project (https://dhsprogram.com/data/). The datasets analyzed comprise the Rwanda Demographic and Health Survey (RDHS) 2019–2020 and 2025 files, specifically the 2019–2020 Household Recode (RWHR81FL), Individual Women’s Recode (RWIR81FL), and HIV Test Results Recode (RWAR81FL), and the corresponding 2025 Household Recode (RWHR91FL), Individual Women’s Recode (RWIR91FL), and HIV Test Results Recode (RWAR91FL). Access to these third-party datasets is subject to The DHS Program’s registration and project approval requirements because the datasets contain sensitive individual-level health and biomarker information. These access requirements apply equally to other researchers seeking to obtain the data. The authors did not receive any special access privileges. All R scripts used to reproduce the analyses are provided in the Supporting Information (S1 File).

